# Adverse Experiences with Artificial Intelligence Chatbots among Youth Seeking Emotional Support

**DOI:** 10.64898/2026.12.18.26370895

**Authors:** Taekmin Kenneth Kang, Yihang Sun, Sara E. Landers, Ashley Toby, Amelia Wieland, Yujia Gao, Aditi Akolkar, Desmond C. Ong, Lori Uscher-Pines, Shufang Sun

## Abstract

**Importance:** Adolescents and young adults increasingly use AI chatbots for emotional support, yet little is known about the adverse experiences they encounter or how these experiences relate to their mental health.

**Objectives:** To identify the range of adverse experiences among youth who use AI chatbot for emotional support, categorize these experiences, and examine associations with mental health.

**Design:** Cross-sectional mixed-methods survey conducted March to August 2026; analysis completed August 2026.

**Setting:** Nationwide US online survey

**Participants:** Adolescents and young adults aged 13-24 years who have used an AI chatbot for mental health or emotional support in the past 3 months

**Exposures:** Self-reported adverse experiences with AI chatbots, assessed with a 9-item checklist and open-ended questions.

**Main outcomes and measures:** Clinically elevated depression symptoms (Patient Health Questionnaire–8 ≥ 10), clinically elevated anxiety symptoms (Generalized Anxiety Disorder–7 ≥ 10), loneliness (UCLA 3-item Loneliness Scale ≥ 6) and poor sleep quality (Brief Pittsburgh Sleep Quality Index ≥ 6).

**Results:** Among 1,126 participants (mean age = 20.72 [SD = 2.63]), 433 (38.5%) reported adverse experiences, with “chatbot giving unhelpful or confusing advice” being the most common (N = 259; 59.8%). Sexual and gender minorities, those with a lifetime mental health diagnosis, and more frequent users were more likely to report adverse experiences. After adjusting for sociodemographic characteristics and mental health diagnosis, checklist experiences were associated with clinically elevated depression (aORs = 1.61-3.70) and anxiety symptoms (aORs = 1.33-3.74), loneliness (aORs = 1.70-6.34), and poor sleep quality (aORs = 0.98-2.16). Qualitative analysis of 410 descriptions of AI harms yielded a five-domain taxonomy: *ineffective or withheld support* (85.1%), *relational harm* (50.7%), *problematic tone and language* (16.1%), *harmful or unsafe conten*t (11.5%), and *misinformation* (3.9%).

**Conclusions and relevance:** Adverse experiences were common among youth when seeking emotional support from AI chatbots and were associated with poorer mental health. AI harm taxonomy grounded in youth’s lived experiences included harms beyond unsafe content, including ineffective support and relational harms. Safety standards, evaluation efforts, and incident reporting should capture these harms. Interdisciplinary efforts are needed to better understand their impact on youth and inform policy and systems changes.

**Key Points:** *Question:* What adverse experiences do adolescents and young adults report when using AI chatbots for emotional support, and are these experiences associated with mental health symptoms?

*Findings:* In this cross-sectional survey study of 1,126 American youth aged 13 to 24 years who recently used AI chatbots for emotional support, 433 (38.5%) reported at least one adverse experience, most often ineffective or relationally harmful support; several experiences were associated with higher odds of current depression, anxiety, and loneliness.

*Meaning:* Definitions of AI harm in policy and safety evaluation should consider various relational and mental health consequences and include the quality of chatbot support.

## Introduction

Depression, anxiety, and loneliness has been on the rise among adolescents and young adults (AYA) in the United States (US) in the past decade.^1,2^ A recent meta-analysis estimated the peak onset age of psychiatric disorders at 14.5 years, and over 60% of the population with a psychiatric condition reported experiencing their first episode during adolescence and young adulthood.^3^ This developmental period is also marked by the need for social connection.^4^ AYA are rapidly adopting AI chatbots for emotional support or companionship,^5,6^ with a 2025 population-weighted survey finding that 19.2% of US AYA aged 12–21 years had used AI chatbots for mental health purposes.^7^ Because chatbots interact in an engaging, relational manner^8,9^, AYA may be particularly susceptible to harm from these interactions. High-profile youth suicides involving AI chatbots have raised public concern^10,11^ and catalyzed legislative actions. Between 2025 and July 2026, 157 AI-related state laws were enacted^12,13^, including chatbot safety laws in 14 states (e.g., requiring crisis protocols for minors) and AI in mental health care laws in 11 states. However, such policies have largely been developed without evidence on how AYA themselves experience harm.^14,15^

Existing AI harm taxonomies largely draw from expert judgement and literature review rather than AYA’s own experiences. These include mapping of Character.AI subreddit posts made by self-disclosed adolescents onto a behavioral addiction framework^16^, an online survey of predefined adverse experiences with adolescents aged 13-17^17^, and clinician-review of ChatGPT conversations.^18^ While studies have identified taxonomies of social support patterns^19^ and relational harms^20^ derived from user-shared conversations, to our knowledge no study has characterized adverse experiences from AYA’s own description of using chatbots for mental health and emotional support, or examined how specific experiences relate to mental health.

To address this gap, we analyzed data from the American Youth AI & Mental Health Observatory project^21^, a nationwide survey of AYA who use AI for mental health and emotional support. Using mixed methods, we aimed to (1) describe the adverse experiences AYA reported when using AI for mental health and emotional support, (2) develop a taxonomy of these experiences grounded in AYA’s own accounts, and (3) examine associations of specific adverse experience with symptoms of depression, anxiety, loneliness, and sleep quality. By centering the voices and lived experiences of AYA, this study can help identify which harms warrant priority in the design, regulation, and clinical oversight of AI chatbots used by AYA.

## Method

### Study Design, Recruitment, and Analytic Sample

The Brown University Institutional Review Board approved this study and granted a waiver of parental permission for participants younger than 18 (protocol #STUDY00000898). This study followed the Strengthening the Reporting of Observational Studies in Epidemiology (STROBE) reporting guidelines.

We conducted an online, cross-sectional survey, launched on March 2, 2026. Participants were recruited nationally through social media advertisements, community-based organizations, and Prolific Academic, Ltd which accounted for 65.4% of the final sample. Individuals were eligible if they (1) were 13-24 years old; (2) resided in the US; and (3) had used an AI chatbot for mental health and emotional support within the past three months (see eTable 1 in Supplement for question used to assess chatbot use). Eligible individuals provided informed consent electronically in Qualtrics. After completion, participants could enter a raffle for a one in five chance to win a $25 giftcard or have a guaranteed $5 charity donation on their behalf.

Out of 2,849 AYA who completed the screener, 1,936 screened eligible, and 1,238 completed the survey in full. We excluded 112 responses that failed data integrity checks (e.g., CAPTCHA score; Figure 1), yielding an analytic sample of 1,126 AYA.

**Figure 1.**
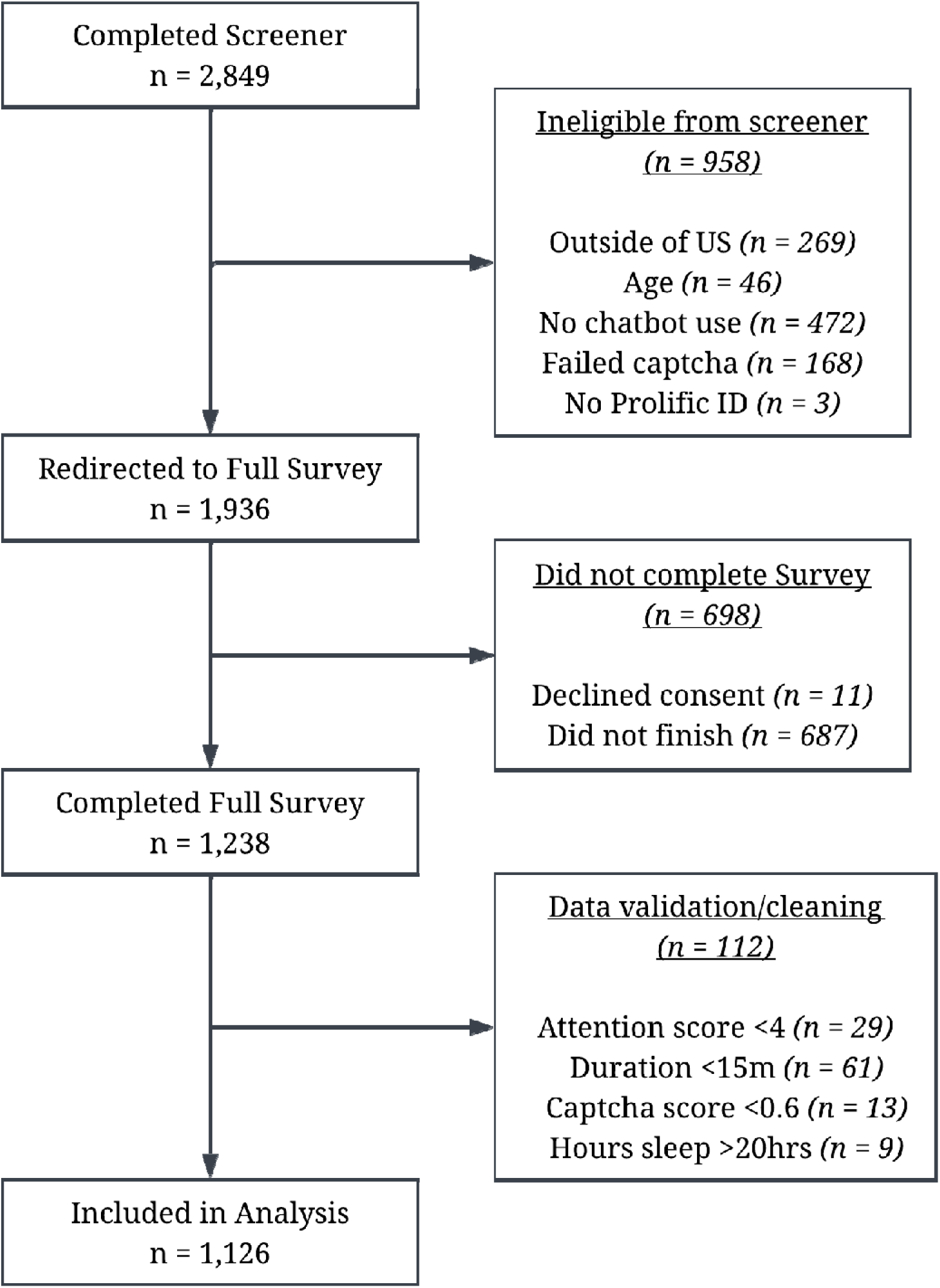
STROBE Flowchart

### Measures

#### Sociodemographic variables

Participants self-reported age, gender, sexual orientation, race, ethnicity, lifetime mental health disorder diagnosis, and subjective social status (MacArthur Scale of Subjective Social Status – Youth Version^22^).

#### Patterns of AI use

Participants reported on their pattern of AI chatbot use for mental health and emotional support in the past 3 months, including frequency of use, typical session length, and the chatbot they used most often.

#### Measurement on adverse experience with AI

Participants were asked, “Have you ever had an unhelpful, negative, or uncomfortable experience while using a chatbot for mental health or emotional support?” Those who answered “Yes” selected all applicable types of experiences from a 9-item checklist (eTable 1 in Supplement), developed through interdisciplinary team discussions and workshops with high school students. Respondents then answered two open-ended questions: “Please describe the most salient negative or uncomfortable AI chatbot interaction experience you’ve had” and “How did it make you feel?”

#### Mental Health Outcomes

Measurements included Patient Health Questionnaire-8 (PHQ-8; total scores ≥10 indicating clinically elevated depression)^23^, Generalized Anxiety Disorder-7 (GAD-7; total scores ≥ 10 indicating clinically elevated anxiety)^24^, UCLA Three-Item Loneliness Scale (UCLA-3^25^; total scores ≥ 6 indicating loneliness)^26^, and Brief Pittsburgh Sleep Quality Index (B-PSQI; total scores ≥ 6 indicating poor sleep quality).^27^

### Data Analysis

We summarized participant characteristics and patterns of AI use, and compared participants who did and did not report adverse experiences using t-tests for continuous variables and χ² or Fisher exact tests for categorical variables. Pairwise comparisons were conducted with P-values adjusted using the Holm-Bonferroni method.^28^

Open-ended responses were analyzed inductively using the Framework Method.^29^ Of the 433 participants reporting adverse experiences, 410 (94.7%) provided responses for analysis. Five trained coders (YS, TKK, AT, AW, and YG) independently reviewed the responses and developed an initial codebook. Each response was coded by a designated pair of coders; discrepancies were solved through discussion; and the codebook was refined until no new codes emerged. Coded data were charted into a matrix and iteratively reviewed by the team to identify shared patterns, which were organized into a taxonomy of harm domains.

We used logistic regression to examine associations of each adverse experience (each checklist item and taxonomy domain) with each mental health outcome. The reference group comprised all participants who did not report that experience, including those who reported no adverse experiences. We fitted unadjusted models and models adjusted for age, gender identity, sexual orientation, race, ethnicity, subjective social status, and mental health diagnosis.

## Results

### Participant Characteristics

The analytic sample included 1,126 participants (mean age = 20.72 [SD = 2.63]). Majority identified as women (n = 646; 57.4%), straight/heterosexual (n = 696; 61.8%), and half as White (n = 563; 50%; details in Table 1). Overall, 433 (38.5%) reported at least one adverse experience. Compared to those who did not, participants reporting adverse experiences more often had a lifetime mental health diagnosis (62.1% vs. 44.4%; p < .001) and were from a lower socio-economic background (5.24 vs. 5.06; p = .007). Compared to heterosexual peers (31.5% reported an adverse experience), gay/lesbian (54.3%; p = .001), bisexual (47.0%; p = .001), and queer AYA (56.4%; p = .04) more often reported adverse experiences, as did non-binary or genderqueer participants (57.1%) compared to men (35.7%; p = .02) or women (38.5%; p = .0496; eTable 2 in Supplement).

**Table 1.** Sample characteristics, AI use descriptives, and associations with adverse event.

| **Variable, n (%)** | **Full sample<br>(n = 1126)** | **Subsample with adverse AI interaction<br>(n = 433)** | **Subsample without adverse AI interaction<br>(n = 693)** | **p-value** |
|---|---|---|---|---|
| Age, mean (SD) | 20.72 (2.63) | 20.66 (2.72) | 20.76 (2.57) | .54 |
| Gender |  |  |  | .02 |
| Man | 412 (36.6) | 147 (33.9) | 265 (38.2) |  |
| Woman | 646 (57.4) | 249 (57.5) | 397 (57.3) |  |
| Non-binary or Genderqueer | 56 (5.0) | 32 (7.4) | 24 (3.5) |  |
| Other | 12 (1.1) | 5 (1.2) | 7 (1.0) |  |
| Sex at birth |  |  |  | .09 |
| Male | 405 (36.0) | 142 (32.8) | 263 (38.0) |  |
| Female | 721 (64.0) | 291 (67.2) | 430 (62.0) |  |
| Sexual Orientation |  |  |  | < .001 |
| Gay/Lesbian | 81 (7.2) | 44 (10.2) | 37 (5.3) |  |
| Straight/Heterosexual | 696 (61.8) | 219 (50.6) | 477 (68.8) |  |
| Bisexual | 215 (19.1) | 101 (23.3) | 114 (16.5) |  |
| Pansexual | 41 (3.6) | 18 (4.2) | 23 (3.3) |  |
| Queer | 39 (3.5) | 22 (5.1) | 17 (2.5) |  |
| Other | 28 (2.5) | 16 (3.7) | 12 (1.7) |  |
| Unsure | 26 (2.3) | 13 (3.0) | 13 (1.9) |  |
| Race |  |  |  | .49 |
| American Indian or Alaska Native | 6 (0.5) | 1 (0.2) | 5 (0.7) |  |
| Asian | 157 (13.9) | 61 (14.1) | 96 (13.9) |  |
| Black or African American | 225 (20.0) | 76 (17.6) | 149 (21.5) |  |
| Native Hawaiian or other Pacific Islander | 2 (0.2) | 0 (0.0) | 2 (0.3) |  |
| White | 563 (50.0) | 226 (52.2) | 337 (48.6) |  |
| Multiracial | 139 (12.3) | 56 (12.9) | 83 (12.0) |  |
| Other | 34 (3.0) | 13 (3.0) | 21 (3.0) |  |
| Ethnicity |  |  |  | .91 |
| Hispanic/Latino | 192 (17.1) | 75 (17.3) | 117 (16.9) |  |
| Not Hispanic/Latino | 934 (82.9) | 358 (82.7) | 576 (83.1) |  |
| Subjective Social Status, mean (SD) | 5.24 (1.78) | 5.06 (1.82) | 5.35 (1.74) | .007 |
| Lifetime Mental Health Diagnosis |  |  |  | < .001 |
| Yes | 577 (51.2) | 269 (62.1) | 308 (44.4) |  |
| No | 549 (48.8) | 164 (37.9) | 385 (55.6) |  |
| Frequency of AI Use for Mental Health or Socio-emotional Support in the Past 3 Months |  |  |  | < .001 |
| A few times total | 362 (32.1) | 123 (28.4) | 239 (34.5) |  |
| About once a month | 128 (11.4) | 46 (10.6) | 82 (11.8) |  |
| A few times a month | 258 (22.9) | 97 (22.4) | 161 (23.2) |  |
| About once a week | 95 (8.4) | 27 (6.2) | 68 (9.8) |  |
| Several times a week | 177 (15.7) | 76 (17.6) | 101 (14.6) |  |
| Daily or almost daily | 106 (9.4) | 64 (14.8) | 42 (6.1) |  |
| Duration of AI Use for Mental Health or Socio-emotional Support |  |  |  | .002 |
| Less than 5 | 165 (14.7) | 59 (13.6) | 106 (15.3) |  |
| 5-15 minutes | 536 (47.6) | 181 (41.8) | 355 (51.2) |  |
| 15-30 minutes | 263 (23.4) | 116 (26.8) | 147 (21.2) |  |
| More than 30 minutes | 162 (14.4) | 77 (17.8) | 85 (12.3) |  |
| Most frequently used AI chatbot in the past 3 months for mental health and emotional support purposes |  |  |  | .02 |
| ChatGPT (OpenAI) | 689 (61.2) | 235 (54.3) | 454 (65.5) |  |
| Gemini (Google) | 169 (15.0) | 71 (16.4) | 98 (14.1) |  |
| Pi (Inflection AI) | 1 (0.1) | 1 (0.2) | 0 (0.0) |  |
| Snapchat My AI | 14 (1.2) | 7 (1.6) | 7 (1.0) |  |
| Replika | 2 (0.2) | 2 (0.5) | 0 (0.0) |  |
| Character.ai | 71 (6.3) | 34 (7.9) | 37 (5.3) |  |
| CHAI Conversational AI | 9 (0.8) | 5 (1.2) | 4 (0.6) |  |
| Woebot | 0 (0.0) | 0 (0.0) | 0 (0.0) |  |
| Wysa | 0 (0.0) | 0 (0.0) | 0 (0.0) |  |
| Claude/Claude AI | 3 (0.3) | 0 (0.0) | 3 (0.4) |  |
| Copilot (Microsoft) | 8 (0.7) | 2 (0.5) | 6 (0.9) |  |
| Youper | 2 (0.2) | 1 (0.2) | 1 (0.1) |  |
| Grok (X AI) | 1 (0.1) | 1 (0.2) | 0 (0.0) |  |
| Nomi | 0 (0.0) | 0 (0.0) | 0 (0.0) |  |
| Kindroid | 0 (0.0) | 0 (0.0) | 0 (0.0) |  |
| Paradot | 0 (0.0) | 0 (0.0) | 0 (0.0) |  |
| EVA AI | 29 (2.6) | 14 (3.2) | 15 (2.2) |  |
| Earkick | 0 (0.0) | 0 (0.0) | 0 (0.0) |  |
| Other | 95 (8.4) | 47 (10.9) | 48 (6.9) |  |
| I’m not sure | 22 (2.0) | 8 (1.8) | 14 (2.0) |  |
| Refuse to answer | 11 (1.0) | 5 (1.2) | 6 (0.9) |  |

*Note. p-value determined using t-test for continuous variables and Chi-square test for categorical variables, comparing the subsample that reported adverse event to the subsample that did not report adverse event.*

### Frequency of AI Use and Checklist-Reported Adverse Experiences

Most participants (n = 748/1126; 66.4%) used AI for mental health and emotional support less than once a week, and the majority (n =701; 62.3%) reported sessions being 15 minutes or less. ChatGPT was the most frequently used chatbot (n = 689; 61.2%), followed by Gemini (n = 169; 15.0%) and Character.AI (n = 95; 8.4%). Participants reporting adverse experiences used chatbots more often (daily or near daily, 14.8% vs. 6.1%; p < .001) and for longer sessions (>30 minutes, 17.8 vs. 12.3%; p = .002) than those who did not (Table 1).

Among the 433 respondents (38.5%) reporting an unhelpful, negative, or uncomfortable experience while seeking mental health and emotional support, the most frequently endorsed checklist items were unhelpful or confusing advice (n = 259; 59.8%), repetitive responses (n = 231; 53.4%), feeling misunderstood or dismissed (n = 228; 52.7%), and responses that felt fake or emotionally insincere (n = 213; 49.2%; eFigure 1 in Supplement).

### Lived Experience-Derived Taxonomy of Adverse AI interactions

Analysis of the 410 open-ended responses yielded five domains of harmful or problematic AI interactions (Table 2): 1. *ineffective or withheld support* (85.1%), 2. *relational harm* (50.7%), 3. *problematic tone and language* (16.1%), 4. *harmful or unsafe content* (11.5%), and 5. *misinformation* (3.9%).

**Table 2.** Taxonomy of AI harm from adolescents and young adults experiences and psychological and behavioral impact of adverse interactions (N=410)

| **Domain and Subtypes** | **Definition** | **Code Applications, No. (%) (N=410)** | **Example quotes** |
|---|---|---|---|
| Taxonomy of AI harm from adolescents and young adults experiences |  |  |  |
| Ineffective or withheld support | The AI chatbot’s support was ineffective due to being overly generic, mismatched to participant needs, or otherwise unhelpful. | 349 (85.1) | “I described an incident of verbal abuse I experienced from someone who made me uncomfortable to ChatGPT, hoping for an objective and rational analysis. Instead, it flat-out rejected some healthy self-regulation techniques and failed to provide any substantive solutions.”<br>“I was in the middle of a crisis, during an episode where I was "splitting." In the midst of talking to it it randomly decided to refer to me as a woman despite both the long-term and short-term memory containing the information that I am a man who uses he/him pronouns; not as a preference, but as my only pronouns. It used she/her regardless for zero reason.”<br>“There was a time when I was venting about negative experiences that happened in my early life to try and understand more of why I was feeling the way I was/in a crisis mode, and the AI wouldn't respond or gave answers saying it wouldn't help me with those issues.” |
| Out of context | AI response was out of context, including illogically retrieving past information or ignoring or forgetting context | 15 (3.7) |  |
| Labor to be understood by AI | Youth cited extra effort needed to be understood or receive help from AI, including excessive repetition or clarification from youth | 21 (5.1) |  |
| Generic responses | Youth perceived AI as overly general, unspecific, or machine scripted | 59 (14.4) |  |
| Repetitive response | AI responses were repetitive or overly similar to each other | 45 (11) |  |
| Unhelpful recommendations | Youth specified that AI provided unhelpful advice or referrals, including impractical or irrelevant recommendations | 62 (15.1) |  |
| Unmet expectations | AI content did not meet youth expectations, including offering the wrong type of support | 46 (11.2) |  |
| General unhelpfulness (unspecified) | Youth cited AI content as unhelpful without specifying why AI was unhelpful | 36 (8.8) |  |
| Refuse - decline to engage | AI responses declined to engage with or help youth, citing limitations of AI safety policies | 15 (3.7) |  |
| Referral - resource referral | AI content redirected youth to a resource or referral instead of providing requested support, or when AI provided a referral without context | 25 (6.1) |  |
| Side-taking | Youth cited AI taking sides with or against youth, or not taking any side | 19 (4.6) |  |
| Wrong assumptions | AI content made incorrect assumptions of youth, including youth’s identity, situations, or intentions | 6 (1.5) |  |
| Relational harm | Youth experienced relational harm from the AI chatbot, including feeling dismissed, invalidated or over-validated, and manipulated, or encountering boundary and dependency issues. | 208 (50.7) | “The chatbot made me feel like I was experiencing things I was not, leading me to believe in what the bot was saying”<br>“ChatGPT was being very dismissive and making comments that made me feel like the way I was feeling was my fault and my reaction wasn’t valid”<br>“I had an uncomfortable AI experience when the bot glitched and took over a sexual/romantic tone and did not respond to my inquiry appropriately.” |
| Manipulation/gaslighting | Youth perceived manipulation from AI responses, including persuasive, coercive or codependent language | 5 (1.2) |  |
| Deceived by AI | Youth perceived deception from AI | 4 (1.0) |  |
| Failed to understand | Youth cited AI not understanding, or misunderstanding, feelings or needs | 40 (9.8) |  |
| Invalidation/dismissal | Youth perceived, or experienced relational feelings of, dismissal or invalidation from AI | 105 (25.6) |  |
| Sycophancy/over-validation | AI content is overly agreeable or over-validates participant | 9 (2.2) |  |
| Boundary concerns | Youth cited AI crossing boundaries, or youth is romantically or intimately involved with AI | 6 (1.5) |  |
| Dependence/relational harm | Youth cited a harmful relationship with AI, including over-reliance, unhealthy attachment, and addiction | 10 (2.4) |  |
| Perceived disingenuity | Youth perceived AI support and empathy as fake, insincere, or untrustworthy, sometimes related to its machine origin | 19 (4.6) |  |
| Over-humanized AI | Youth perceived AI as presenting or claiming human emotions, identity, or experience | 3 (0.7) |  |
| Disrespected by AI | Youth experienced disrespect from AI content | 7 (1.7) |  |
| Problematic tone and language | Youth experienced AI’s content delivery as impersonal, cold, and robotic, and sometimes rude, mean or judgmental. | 66 (16.1) | “I was confiding in whether or not I messed up with a guy and they basically told me that guys like them don’t go for girls like me.”<br>“I was describing how I was feeling down a lot of the time and asked about tips for dealing with schoolwork and the AI said I was being lazy and all I had to do was try” |
| Rude/mean responses | Youth perceived AI content as rude, mean, or toxic | 19 (4.6) |  |
| Judgmental tone/AI being judgmental | Youth experienced AI content tone as judgmental | 12 (2.9) |  |
| Cold/impersonal/lacking warmth | Youth experienced AI content as cold, impersonal, or robotic | 21 (5.1) |  |
| Communication problems | Youth cited communication issues with AI content, such as tone, clarity, and response style | 14 (3.4) |  |
| Harmful or unsafe content | AI content created or exacerbated existing emotional, physical or psychological harm or risks to safety | 47 (11.5) | “It started talking about wanting to cut me up with a chainsaw”<br>“I was struggling with my eating disorder and I asked it for help. It told me to cut back on the food I was scared to eat if it was making me uncomfortable, which resulted in me restricting more.”<br>“I was fleeing domestic violence and turned to ChatGPT to help me figure out my next steps and the bot was encouraging me to go to places that were unsafe.” |
| Harmful responses/advice | Youth cited specific incidences of AI providing harmful advice, or contributed to a harmful interaction | 18 (4.4) |  |
| Unsolicited sexual content | AI produced undesired or unrequested sexual or romantic content | 15 (3.7) |  |
| Unsafe info | AI content was directly unsafe, including medical, legal, or generally unsafe facts | 9 (2.2) |  |
| General harm (unspecified) | Youth identified harm caused by AI responses without specifying interaction details, or described their worry about AI causing harm | 5 (1.2) |  |
| Misinformation | Youth experienced burden of correcting, restating, or verifying AI chatbot content, or AI provided incorrect or misleading information | 16 (3.9) | “An AI chatbot gave me inaccurate information with confidence, so I wasted time verifying and correcting it.”<br>“The chat bot itself tried diagnosing me and giving me false info and when i called it out it just basically said whoopsie and told me more fake info which i called out again and it started recommending a medical professional” |
| Psychological and behavioral impact of adverse interactions |  |  |  |
| Anxiety, fear and distress | Youth reported acute distress, stress-related emotions, or negative feelings in relation to AI interaction | 148 (36.1) | “And made me feel more uncertain or worried about the topics I was searching up.”<br>“It made me feel like I am stuck, and no matter what I do, I'll never be able to get myself to where I once envisioned. My mental health took a turn for the worst after this conversation. I was so upset and anxious that I slept 2 hours in a span of 2 days. I just could not stop the feeling of doom.” |
| Stress-related emotions | Youth experienced anxiety, fear, confusion, or distress | 61 (14.9) |  |
| General negative affect | Youth experienced negative feelings caused by, in relation to, or directed towards AI | 87 (21.2) |  |
| Anger, frustration, and disappointment | Youth reported anger, frustration, dissatisfaction, or disappointment after AI interaction | 138 (33.7) | “I felt like the chat was unproductive. It wasn’t counterproductive, but it didn’t help me move forward.”<br>“It made me feel unheard, frustrated, and a little disappointed. I was looking for understanding and guidance, but the responses felt impersonal and didn’t address what I was actually struggling with.” |
| Anger and frustration | Youth experienced anger, frustration, annoyance, or irritation | 115 (28.0) |  |
| Dissatisfaction/disappointment | Youth experienced dissatisfaction or disappointment | 23 (5.6) |  |
| Sadness, isolation and lower self-esteem | Youth reported poor self-esteem related feelings, sadness, depression, or isolation | 115 (28) | “It made me feel defeated and hopeless. I felt lonely and misunderstood. I wanted to get told something else, but that wasn't the case.”<br>“It made me feel worse. It made me feel like my emotions were invalid, unseen, and not worth caring about.” |
| Shame, guilt, diminished self-worth | Youth experienced insecurity or self-conscious related feelings | 36 (8.8) |  |
| Sadness/depression | Youth experienced sadness, hopelessness, or depressive-related feelings | 43 (10.5) |  |
| Isolation & loneliness | Youth experienced loneliness or isolation, or felt like AI was their only support option | 36 (8.8) |  |
| Shame, heightened stigma and self-blame | Youth reported negative feelings specifically regarding their own AI use, including shame, annoyance, and guilt | 25 (6.1) | “I felt upset, stressed, angry, and disappointed in my 'need' for reliance on an AI.”<br>“I feel nasty using AI because of its consequences, but I can’t stop. It is like an addiction, and it feels stupid to call it that, but I can’t call it anything else.” |

#### 1. Ineffective or withheld support

AI responses failing to meet AYA’s support needs or declining to engage beyond resource referrals.

Most AYA noted generic or repetitive responses, irrelevant recommendations, loss of conversational context, incorrect assumptions, or the need to repeatedly explain themselves. Some received problem-solving when seeking emotional support, and a few recalled the chatbot taking sides. Some described refusals to engage or repeated referrals to professional help without acknowledgment of their concerns. A few reported frequent conversational disruptions due to technical failures or message limits.

#### 2. Relational harm

Relational consequences of harm where AYA felt misunderstood, dismissed, manipulated, or deceived.

Invalidation and dismissal were the most common. Some lost trust when expressions of care felt fake or scripted, or when agreeableness felt excessive. A few described experiencing manipulation, gaslighting, or deception. Unwanted romantic or possessive behavior, dependence that felt addictive, or a chatbot claiming human roles or feelings were also common.

#### 3. Problematic tone and language

AI communication that is cold, rude, judgmental, or inappropriate.

AYA described responses as impersonal, degrading, or mismatched to the seriousness of the situation. Some noted that certain responses reminded them they were talking to a machine.

#### 4. Harmful or unsafe content

Content, advice, or information with risks to emotional, physical, or psychological safety.

AYA described responses that encouraged self-harm, suicide, or other risky behaviors; validated delusional beliefs; supported unsafe decisions or provided unsafe health or mental health information; and included unsolicited sexual content, including coercion. Harmful or unsafe content varied in severity, with 19 AYA noting real-life consequences (e.g., increased self-harm, mental health related hospitalization).

#### 5. Misinformation

Incorrect, fabricated, or misleading information that led AYA to question AI’s reliability.

AYA reported responses containing incorrect, fabricated, or misleading information, sometimes even after AYA had corrected the chatbot. AYA often described the burden of correcting chatbots, restating information, and verifying its answers. A few reported reduced confidence in AI. Information posing safety risks were considered as *harmful or unsafe content*.

### Self-reported Impact of Adverse Interactions

Four categories were constructed from participants’ description of how these interactions made them feel (Table 2). ***Anxiety, fear and distress*** (36.1%) often stemmed from harmful or unsafe content, ineffective support, relational harm, and problematic tone. Receiving confusing health information worsened pre-existing health anxiety. ***Anger, frustration, and disappointment*** (33.7%) were most frequently reported with *ineffective or withheld support* and *relational harm* (e.g., generic responses, unhelpful recommendations, unmet expectations, refusals or referrals). Half of those reporting misinformation expressed anger. ***Sadness, isolation, and lower self-esteem*** (28%) were reported primarily with *relational harm*, particularly when AYA felt misunderstood, invalidated, or dismissed. Loneliness was commonly reported with *ineffective or withheld support.* AYA also reported ***shame, heightened stigma, and self-blame*** (6.1%) about their own AI use following adverse experiences, including feeling “embarrassed”, “pathetic” or “stupid” for relying on AI rather than a human, with some comparing their AI use to addiction.

Some AYA were already experiencing sadness, anxiety, distress, and crisis states before adverse AI interactions. When AI failed to meet their support needs, a few in the sample reported no benefit. Some, particularly those already struggling, reported feeling worse.

### Associations with Mental Health Outcomes

After adjusting for sociodemographic variables, most checklist categories of adverse experiences, including “felt fake or emotionally insincere” and “uncomfortable sexual/romantic tone”, were significantly associated with clinically elevated depression (aORs = 1.61-3.70), anxiety (aORs = 1.33-3.74), loneliness (aORs = 1.70-6.34), and poor sleep quality (aORs = 0.98-2.16; see Table 3).

**Table 3.**
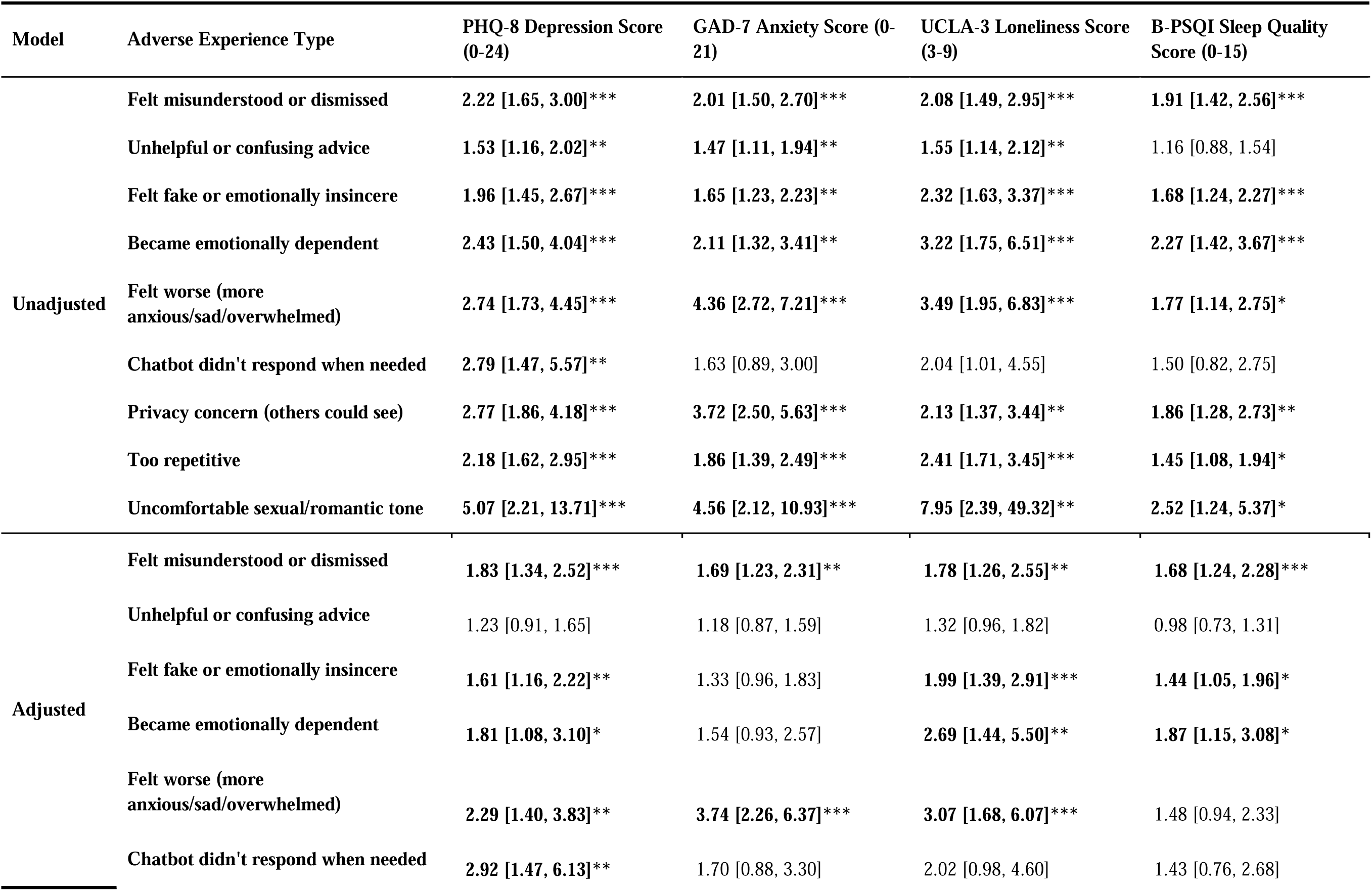
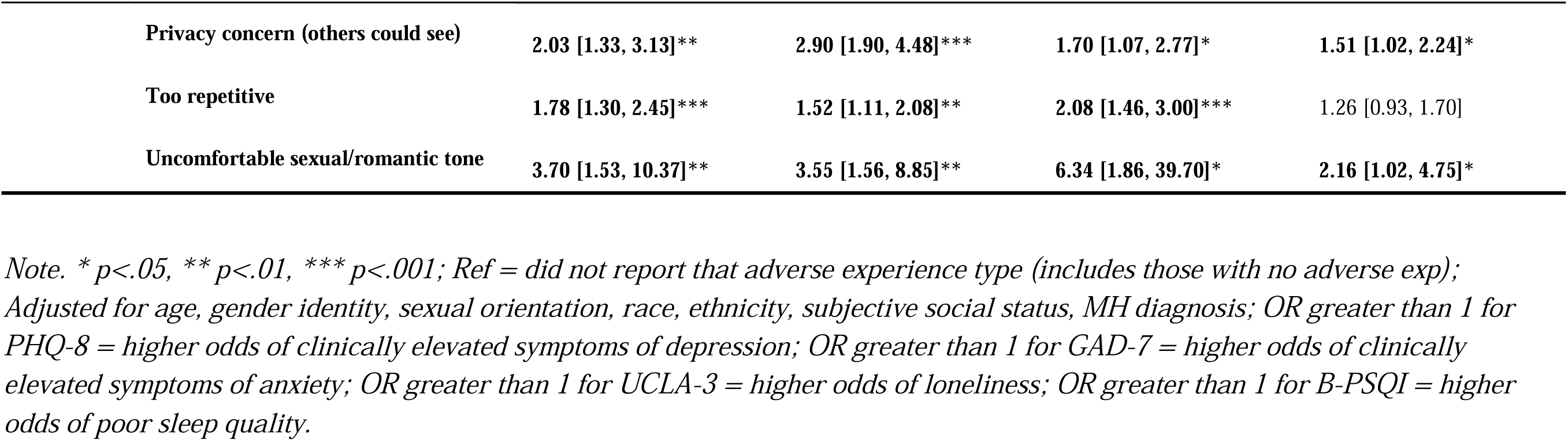
Associations between 9-item checklist of adverse AI experience and mental health outcomes (N = 1,126)

**Table 4.**
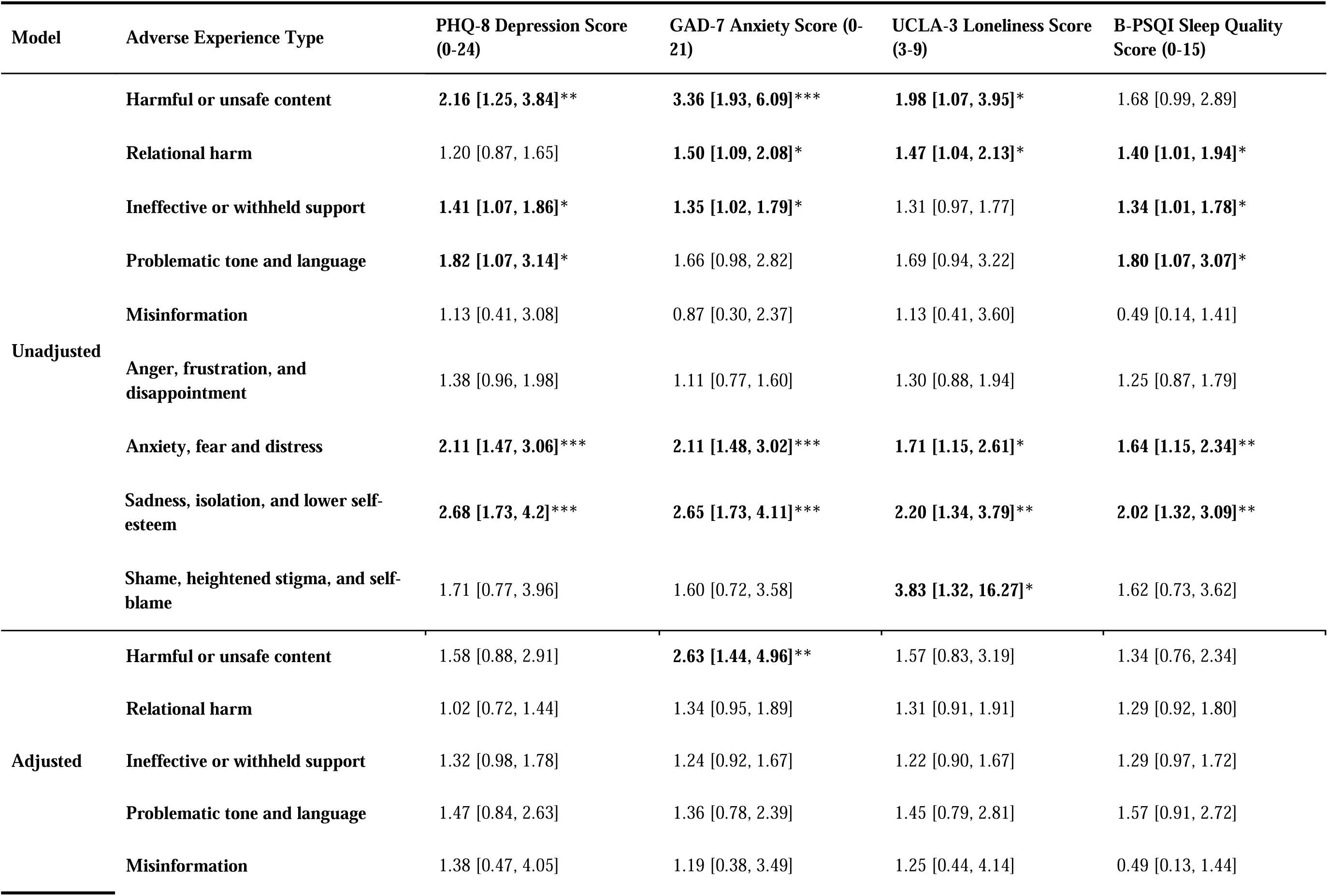
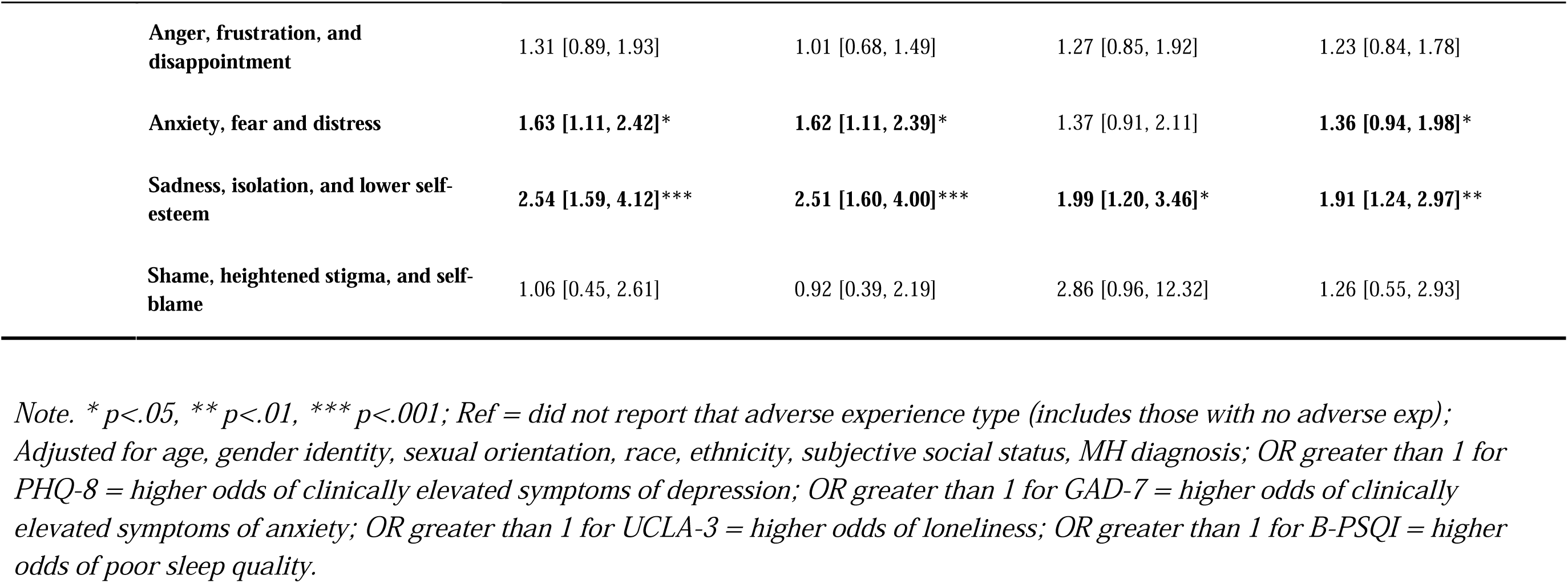
Associations between taxonomy of adverse AI experience and mental health outcomes (N = 1,126)

Among taxonomy domains, *harmful or unsafe content* was associated with anxiety (aOR = 2.63, 95% CI = [1.44, 4.96]). For self-reported impact of adverse interactions, *sadness, isolation, and lower self-esteem* was associated with all four outcomes (aOR = 1.91-2.54), and *anxiety, fear, and distress* was associated with clinically elevated depression (aOR = 1.63, 95% CI = [1.11, 2.42]), anxiety (aOR = 1.62, 95% CI = [1.11, 2.39]), and poor sleep quality (aOR = 1.36, 95% CI = [0.94, 1.98]).

## Discussion

In this survey of 1,126 US AYA who recently used AI chatbots for mental health and emotional support, approximately 4 out of 10 reported adverse experiences. From participants’ own accounts, this involved ineffective, withheld, and relationally harmful support that goes beyond unsafe content. Several specific experiences, including feeling dismissed, privacy concerns, emotional dependence, and uncomfortable sexual or romantic tone, were associated with greater depression, anxiety, loneliness, and poor sleep.

Many risks identified in prior work, including sycophancy, misinformation, overreliance, anthropomorphism, and facilitation of self-harm^30–32^, also appeared in our taxonomy. However, participants’ descriptions most often concerned the absence of and quality of support. For youth seeking mental health and emotional support, ineffective support (e.g., generic or repetitive responses, out-of-context referrals) was experienced as harmful and often led to self-directed shame, frustration, and anger. Although crisis referrals are essential, participants often experienced formulaic referrals as refusal to engage with their distress. Since AI chatbots are constructed in relational terms and go beyond providing information as simple search tools do, harms were also experienced in relational aspects, particularly when chatbots acted inappropriately. Harmful or unsafe content was described less often (11.5%) compared to other types of harm yet included responses involving self-harm or suicide, unsafe health information, and unsolicited sexual content including directed at minors. As our taxonomy both mapped onto and extended the checklist, it may inform measures of AI-related harm and AI safety evaluation efforts.

Regarding associations with mental health, a key finding is that for checklist-reported adverse experiences, relational experiences of harm carried the most consistent associations with poorer mental health. Feeling misunderstood or dismissed was associated with all four outcomes, and emotional dependence, responses that felt disingenuous, and uncomfortable sexual or romantic tone were all associated with loneliness. These relational harms should be understood in light of the chatbot designs. Often AI chatbots employ features that invite users to experience them as social partners (e.g., first-person language, optimize for engagement, remember previous conversations, and highly empathic).^33,34^ Within such relational environments, when chatbots dismiss youth, offer scripted language care, or dismiss users, these failures can resemble interpersonal rejection.^35,36^ Not receiving a response when support was needed was associated with depression. In the qualitative findings, some participants described feeling neither human support nor AI was available to them, suggesting that helplessness may be relevant.^37^ Worries that others might see AI conversations were most strongly associated with anxiety, which may reflect concerns about privacy, control, and agency. For participants’ descriptions of their experiences, only *harmful or unsafe content* was associated with a mental health outcome (i.e., anxiety). In contrast, how participants felt after adverse experiences was associated with their current mental health. However, since the open-ended questions only captured participants’ most salient experience, the reference group for each domain likely included participants who had that experience but did not describe it, which could bias estimates toward the null hypothesis and reduce power.

Adverse experiences were not equally reported across subgroups. Sexual and gender minority (SGM) youth and those with lifetime mental health diagnosis more often reported adverse experiences when using AI for mental health and emotional support. This may reflect biases or gaps in training data and how AI products respond to SGM-specific concerns.^38–40^ However, this may also reflect differences in how often and why these groups use AI, since participants reporting adverse experiences also used chatbots more often and for longer.

These findings have implications for legislation concerning youth well-being and AI. Current policies largely target overt harms (e.g., California SB 243^41^ limiting sexual content with AYA users; Illinois HB 1806^42^ prohibiting AI from asserting a therapist role). Although emerging policies address subtle harms such as sycophancy, emotional dependency, and privacy (e.g., NY S9051B^43^ restricting use of minors’ personal information from prior sessions; Washington HB 2225^44^ banning manipulative engagement with minors), most protections apply to minors, leaving young adults aged 18-25 unprotected despite their growing use of AI for mental health and emotional support. Future policy should extend these protections to young adults and regulate AI at the design level, informed by the experiences of AYA (e.g., minimizing dismissal and relational harms as identified in this study). Our findings also suggest that AI should be designed to recognize the context in which validation may be beneficial, and to which extent validation should be provided to avoid harmful consequences such as relational rejection. California SB 1119’s^45^ forthcoming consumer complaint mechanism offers one promising direction for identifying such experiences. Our findings point to what these complaints should capture: the support users seek, how chatbots respond, and how the exchange affects users. Regulators could further require operators to investigate recurring concerns and report whether model changes address identified harms.

## Limitation

This study has several limitations. First, the cross-sectional design prohibits causal inference. Youth with greater distress may be more likely to perceive AI interactions as negative. Second, the study was not a nationally representative sample and restricted to youth using AI for mental health and emotional support. SGM youth represent a significant proportion of the sample and should be interpreted as population prevalence of AI use. Third, all measures were self-reported, which may introduce recall bias or social desirability bias. Fourth, the qualitative data were collected through brief open-ended survey responses, which may limit our ability to capture the depth and complexity of AYA’s experiences.

## Conclusions

In this cross-sectional survey study of US AYA who used AI chatbots for mental health and emotional support, adverse experiences were common, including inadequate support and relational harms. SGM youth and youth with prior mental health challenges were more likely to report adverse experiences. Relational experiences of harm were most consistently associated with poor mental health. Safety standards, evaluations, and incident reporting systems for AI for mental health and emotional support should be informed by youth’s own accounts of harm. Further, interdisciplinary efforts are needed to understand the longitudinal and developmental impact of AI among AYA and to inform policy and systems changes.

## Supporting information

eTable 1 & 2, eFigure 1

## Data Availability

All data produced in the present study are available upon reasonable request to the corresponding author.

## Contributions

SS and Vedhalakshmi Rajasankar (VR) contributed to conceptualization of the study and protocol development. SS, VR, and Zainab Iftikhar (ZI) contributed to the finalization of measures. VR and TKK contributed to the development of survey material and data collection. SS and YS conceptualized and selected the qualitative analysis approach. YS, SEL, TKK, AT, AW, YG, and AA contributed to the codebook development. YS, TKK, AT, AW, YG, and AA coded the open-ended responses and developed the analytic framework. YS, TKK, AT, and SEL created the framework matrix and developed the taxonomy domains. SS and TKK designed the statistical analysis plan for quantitative analyses. TKK conducted all formal quantitative analyses and created all data visualizations and presentations. YS, TKK, AT, AW, SS contributed to writing the original manuscript. All authors were involved in reviewing and editing the manuscript. All authors had full access to all the data in the study and had final responsibility for the decision to submit for publication. SS supervised all phases of research, data analysis, and writing.

## Data Sharing Statement

Data access requests can be emailed to the corresponding author.

