## Supplementary material for "Adverse Experiences with Artificial Intelligence Chatbots among Youth Seeking Emotional Support": eTable 1 & 2, eFigure 1

**eTable 1.** Questions and Response Options for Measures of AI Chatbot use and Adverse Experiences

|  | Question | Response options |
| --- | --- | --- |
| Frequency of chatbot use in the past 3 months | In the past 3 months, how often have you used an AI chatbot for mental health or emotional support? | A few times total  About once a month  A few times a month  About once a week  Several times a week  Daily or almost daily |
| Average length of use per session | When you use an AI chatbot for mental health or emotional support purposes, how long do your conversations usually last? | Less than 5 minutes  5-15 minutes  15-30 minutes  More than 30 minutes |
| Most frequently used AI chatbot in the past 3 months | Among the AI chatbots you have used, which one of them do you use most frequently in the past 3 months for mental health and emotional support purposes? | ChatGPT  Gemini  Pi  Snapchat My AI  Replika  Character.ai  CHAI Conversational AI  Woebot  Wysa  Claude/Claude AI  Copilot (Microsoft)  Youper  Grok  Nomi  Kindroid  Paradot  EVA AI  Earkick  Other  I’m not sure |
| Adverse experience | Have you ever had an unhelpful, negative, or uncomfortable experience while using a chatbot for mental health or emotional support? (for example, feeling dismissed, not being taken seriously, receiving robotic or impersonal responses, or being given advice that didn’t fit your situation) | Yes  No |
| Type of adverse experience, based on 9-item checklist | You indicated that you have had an unhelpful, negative, or uncomfortable experience using an AI chatbot for mental health. Please answer the following questions based on that: What type of negative experience did you have? [Select all that apply] | I felt misunderstood or dismissed by the AI chatbot  The chatbot gave unhelpful or confusing advice  The chatbot said something that felt fake or emotionally insincere  I felt emotionally dependent on the AI chatbot  I felt more anxious, sad, or overwhelmed after using it  The chatbot didn’t respond when I really needed support  I worried that someone else might see my conversation  AI chatbot was too repetitive with their response  I felt uncomfortable due to overly sexual/romantic tone |
| Adverse experience description | Please describe the most salient negative or uncomfortable AI chatbot interaction experience you’ve had. | [free-response] |
| Adverse experience feeling description | How did it make you feel? | [free-response] |

**eTable 2.** Post Hoc Analyses of Associations Between Sample Characteristics and Adverse AI Experiences

| **Comparison Group** | **Test statistic** | **p-value** | **Adjusted p-value** |
| --- | --- | --- | --- |
| Gender (Fisher’s exact test) | | | |
| Man vs. Woman | OR = 1.13 | .36 | 1.00 |
| **Man vs. Non-binary or Genderqueer** | **OR = 2.40** | **.003** | **.02** |
| Man vs. Other | OR = 1.29 | .76 | 1.00 |
| **Woman vs. Non-binary or Genderqueer** | **OR = 2.12** | **.01** | **.0496** |
| Woman vs. Other | OR = 1.14 | 1.0 | 1.00 |
| Non-binary or Genderqueer vs. Other | OR = 0.54 | .36 | 1.00 |
| Sexual Orientation (Chi-square test) | | | |
| **Gay/Lesbian vs. Straight/Heterosexual** | **χ² = 15.92** | **< .001** | **.001** |
| Gay/Lesbian vs. Bisexual | χ² = 0.99 | .32 | 1.00 |
| Gay/Lesbian vs. Pansexual | χ² = 0.80 | .37 | 1.00 |
| Gay/Lesbian vs. Queer | χ² = 0.0004 | .98 | 1.00 |
| Gay/Lesbian vs. Other | χ² = 0.001 | .97 | 1.00 |
| Gay/Lesbian vs. Unsure | χ² = 0.03 | .87 | 1.00 |
| **Straight/Heterosexual vs. Bisexual** | **χ² = 16.77** | **< .001** | **.001** |
| Straight/Heterosexual vs. Pansexual | χ² = 2.20 | .14 | 1.00 |
| **Straight/Heterosexual vs. Queer** | **χ² = 9.33** | **.002** | **.04** |
| Straight/Heterosexual vs. Other | χ² = 6.97 | .008 | .15 |
| Straight/Heterosexual vs. Unsure | χ² = 3.14 | .08 | 1.00 |
| Bisexual vs. Pansexual | χ² = 0.04 | .85 | 1.00 |
| Bisexual vs. Queer | χ² = 0.82 | .36 | 1.00 |
| Bisexual vs. Other | χ² = 0.66 | .42 | 1.00 |
| Bisexual vs. Unsure | χ² = 0.007 | .93 | 1.00 |
| Pansexual vs. Queer | χ² = 0.80 | .37 | 1.00 |
| Pansexual vs. Other | χ² = 0.70 | .40 | 1.00 |
| Pansexual vs. Unsure | χ² = 0.06 | .81 | 1.00 |
| Queer vs. Other | χ² = 0.00 | 1.00 | 1.00 |
| Queer vs. Unsure | χ² = 0.06 | .80 | 1.00 |
| Other vs. Unsure | χ² = 0.06 | .80 | 1.00 |
| Frequency of AI Use for Mental Health or Socio-emotional Support in the Past 3 Months (Chi-square test) | | | |
| A few times total vs. About once a month | χ² = 0.09 | .77 | 1.00 |
| A few times total vs. A few times a month | χ² = 0.71 | .40 | 1.00 |
| A few times total vs. About once a week | χ² = 0.82 | .37 | 1.00 |
| A few times total vs. Several times a week | χ² = 3.72 | .05 | .48 |
| **A few times total vs. Daily or almost daily** | **χ² = 22.73** | **< .001** | **< .001** |
| About once a month vs. A few times a month | χ² = 0.04 | .84 | 1.00 |
| About once a month vs. About once a week | χ² = 1.08 | .30 | 1.00 |
| About once a month vs. Several times a week | χ² = 1.24 | .27 | 1.00 |
| **About once a month vs. Daily or almost daily** | **χ² = 12.94** | **< .001** | **.004** |
| A few times a month vs. About once a week | χ² = 2.18 | .13 | 1.00 |
| A few times a month vs. Several times a week | χ² = 1.04 | .31 | 1.00 |
| **A few times a month vs. Daily or almost daily** | **χ² = 14.90** | **< .001** | **.001** |
| About once a week vs. Several times a week | χ² = 4.94 | .03 | .26 |
| **About once a week vs. Daily or almost daily** | **χ² = 19.38** | **< .001** | **< .001** |
| Several times a week vs. Daily or almost daily | χ² = 7.38 | .007 | .07 |
| Duration of AI Use for Mental Health or Socio-emotional Support (Chi-square test) | | | |
| Less than 5 vs. 5-15 minutes | χ² = 0.14 | .71 | 1.00 |
| Less than 5 vs. 15-30 minutes | χ² = 2.59 | .11 | .32 |
| Less than 5 vs. More than 30 minutes | χ² = 4.19 | .04 | .16 |
| **5-15 minutes vs. 15-30 minutes** | **χ² = 7.64** | **.006** | **.03** |
| **5-15 minutes vs. More than 30 minutes** | **χ² = 9.53** | **.002** | **.01** |
| 15-30 minutes vs. More than 30 minutes | χ² = 0.35 | .56 | 1.00 |

*Note. Chi-square tests were used for post-hoc analyses; Fisher's exact tests were used when any expected cell count was < 5. P values were adjusted using the Holm–Bonferroni correction for multiple comparisons. All Fisher’s exact test results for “Most frequently used AI chatbot in the past 3 months for mental health and emotional support purposes” were nonsignificant after adjustment.*

**eFigure 1. Prevalence of checklist-reported adverse experiences**

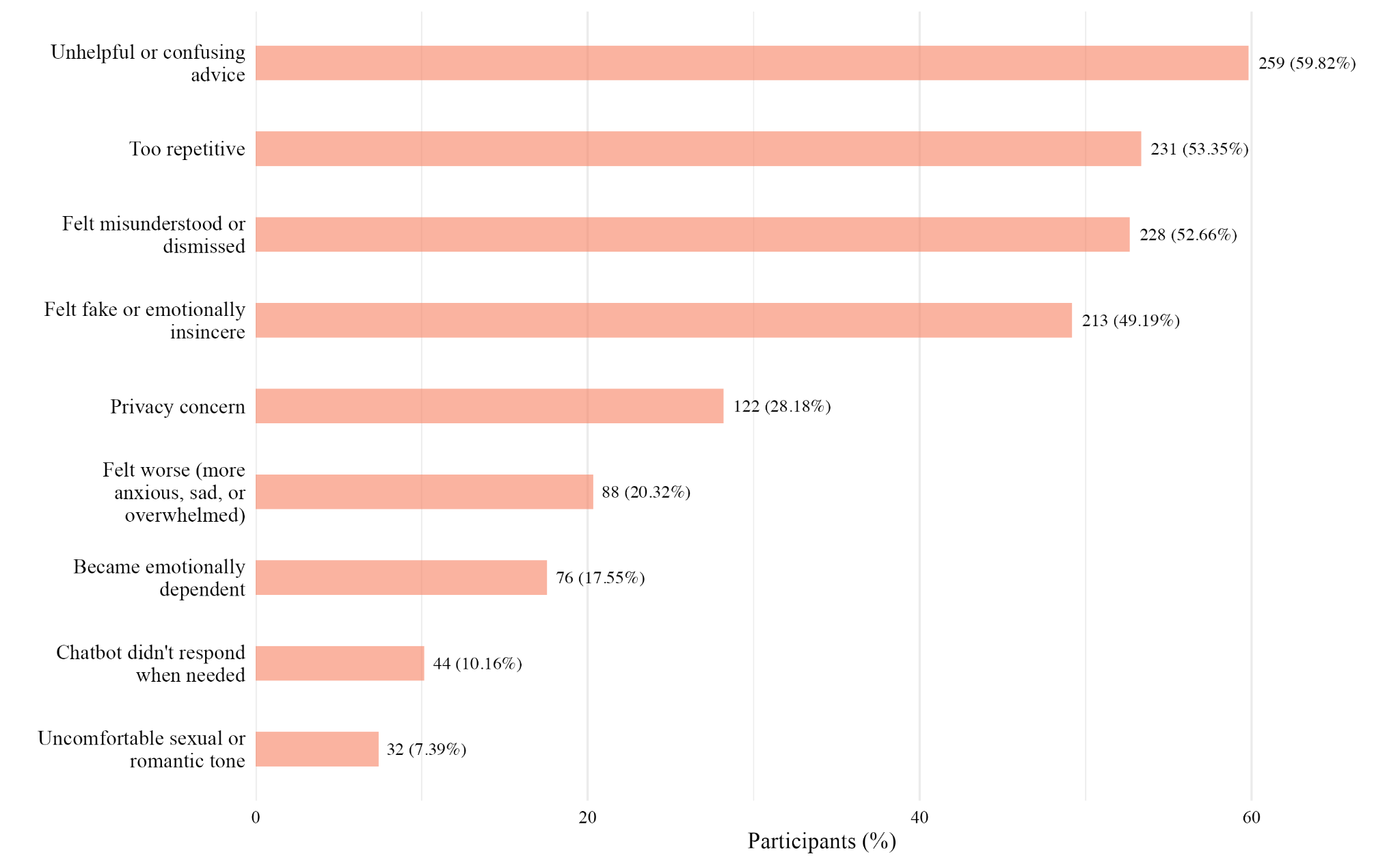
